# Augmented Clinical Reasoning with a Graph-Based Systems Model of Health

**DOI:** 10.64898/2026.12.03.26369578

**Authors:** Chethan Gangireddy, Patrick Wedlock, Ziquan Fu, Eugenie Dulout, David M. Kang, Sonya Makhni, Adam Bly

**Affiliations:** System Inc., New York, NY, United States of America; Mayo Clinic, Rochester, MN, United States of America

## Abstract

**Background:** Large language models (LLMs) struggle with the complexity of real-world end-to-end diagnostic reasoning despite performing well on curated medical licensing examinations. We evaluate a novel graph architecture designed for explainable inference in clinical decision support across diagnostic and evidence synthesis benchmarks.

**Methods:** A knowledge graph-based differential-diagnosis algorithm was compared with general-purpose and healthcare-specific frontier models on Top-1 accuracy using the Medical Information Mart for Intensive Care IV Diagnostic Reasoning Dataset for Clinical Notes (MIMC-IV-DiReCT) dataset. We similarly applied structured evidence from the knowledge graph to an evidence synthesis algorithm to answer 325 multiple-choice questions drawn from the United States Medical Licensing Exam (USMLE) and 500 questions taken from the MedQA dataset.

**Results:** On differential diagnosis using the DiReCT dataset, the graph-based differential diagnosis algorithm achieved a higher average top-1 accuracy of 68.2% (95% CI, 64.5, 71.9), significantly outperforming gpt-5.6-sol (63.9%, 95% CI 59.2, 68.6, p=0.04), claude-opus-4.8 (63.4%, 95% CI 60.4, 66.4, p=0.014, and gemini-3.1-pro (47.2%, 95% CI 43.2, 51.2, p<0.001) and health-specific frontier models (medgemma, 42.7%, 95% CI, 36.0, 49.4, p=< 0.001). The evidence synthesis algorithm scored 100% accuracy on the USMLE Step 1, Step 2 Clinical Knowledge, and Step 3. On MedQA, the synthesis algorithm scored 95.1% (95% CI, 90.2, 100.0), similar to or outperforming Gemini 3.1 Pro (96.1%; 95% CI, 95.8, 96.4), GPT-5.2 (93.9%; 95% CI, 92.1, 95.6), Claude Opus 4.6 (95.2%; 95% CI, 93.40, 97.0), OpenEvidence (89.6%), and UpToDate Expert AI (88.4%).

**Conclusions:** Utilizing a quantitative knowledge graph architecture matches or exceeds frontier LLMs on differential diagnosis and medical examination-style benchmark datasets.

## Introduction

Large language models (LLMs) are gaining adoption as an architecture for clinical decision support (CDS), achieving expert performance on medical licensing examinations and structured vignette benchmarks (1–4). However, performance on curated, exam-style questions has not translated into reliable reasoning on the noisier, longitudinal, incomplete, and at times contradictory data that characterize real clinical encounters (5).

LLMs are prone to well-known vulnerabilities and predictable errors that ultimately undermine trust in their ability to perform in high consequence settings. Health-specific and generalized frontier LLMs produce correct answers despite the absence of critical data and collapse after the introduction of minor distractions (6). Particularly concerning is that, when pressed for justification, LLMs fabricate convincing yet flawed reasoning traces (6) and sources (10). Nevertheless, LLMs continue to be deployed broadly in healthcare.

Post-deployment evaluation of an electronic health record (EHR)-embedded LLM at a large academic medical center recently described a hallucination rate of 0.73 per generation and an inaccuracy rate of 1.6 per generation (7). Less than one-third of generations were free of unsupported claims (7). While harm was not directly measured by the study authors, Wu et al. describe potentially severe errors occurring in 2.9% to 24.6% of cases when evaluating LLM performance over 100 cases where each action was rated by multiple board-certified specialists for clinical appropriateness using WHO harm severity definitions (8).

These limitations are particularly apparent outside of the well-structured vignettes on which LLMs are typically benchmarked. USMLE-style questions are authored to be internally consistent, free of contradictory or missing information, and structured to isolate a single correct diagnosis (1). Real clinical documentation is redundant, temporally scattered, and frequently incomplete (11–13). Architectures which natively manage complex EHR input robustly and provide traceable reasoning may offer incremental value over LLMs alone.

We evaluate a novel quantitative graph-based knowledge architecture for healthcare, the ClinicalGraph, that deterministically models human health and the variables that describe it as one interconnected system. Rather than representing medical knowledge as a flat, semantic ontology of known concepts, the ClinicalGraph encodes nodes and edges with statistical weights, variability, and accretive knowledge, updating as the research, evidence, and interpretations change.

We apply the ClinicalGraph architecture to two clinical decision support applications — evidence synthesis and differential diagnosis — and compare performance to both generalized and health-specific frontier LLMs.

## Methods

### Clinical Graph Architecture

The ClinicalGraph serves as the foundational architecture for the CDS models and algorithms discussed here. The ClinicalGraph is an explainable, EHR-interoperable model of human disease built from scientific research, clinical guidelines, and real-world evidence. Unlike traditional knowledge graphs which represent relationships semantically, the atomic unit of the ClinicalGraph is a statistical finding between two variables. As of Oct. 12, 2026, the ClinicalGraph contains 15,246,167 statistical findings, 6,985,023 statistical variables, 3,208,022 guideline co-occurrences, and 666,281 real-world associations.

The ClinicalGraph is continuously updated through a multi-step pipeline that includes document retrieval and pre-processing, finding extraction and post-processing, grounding and relationship storage, and end-user validation. Figure 1 shows the process by which the Clinical Graph is constructed.

**Figure 1.**
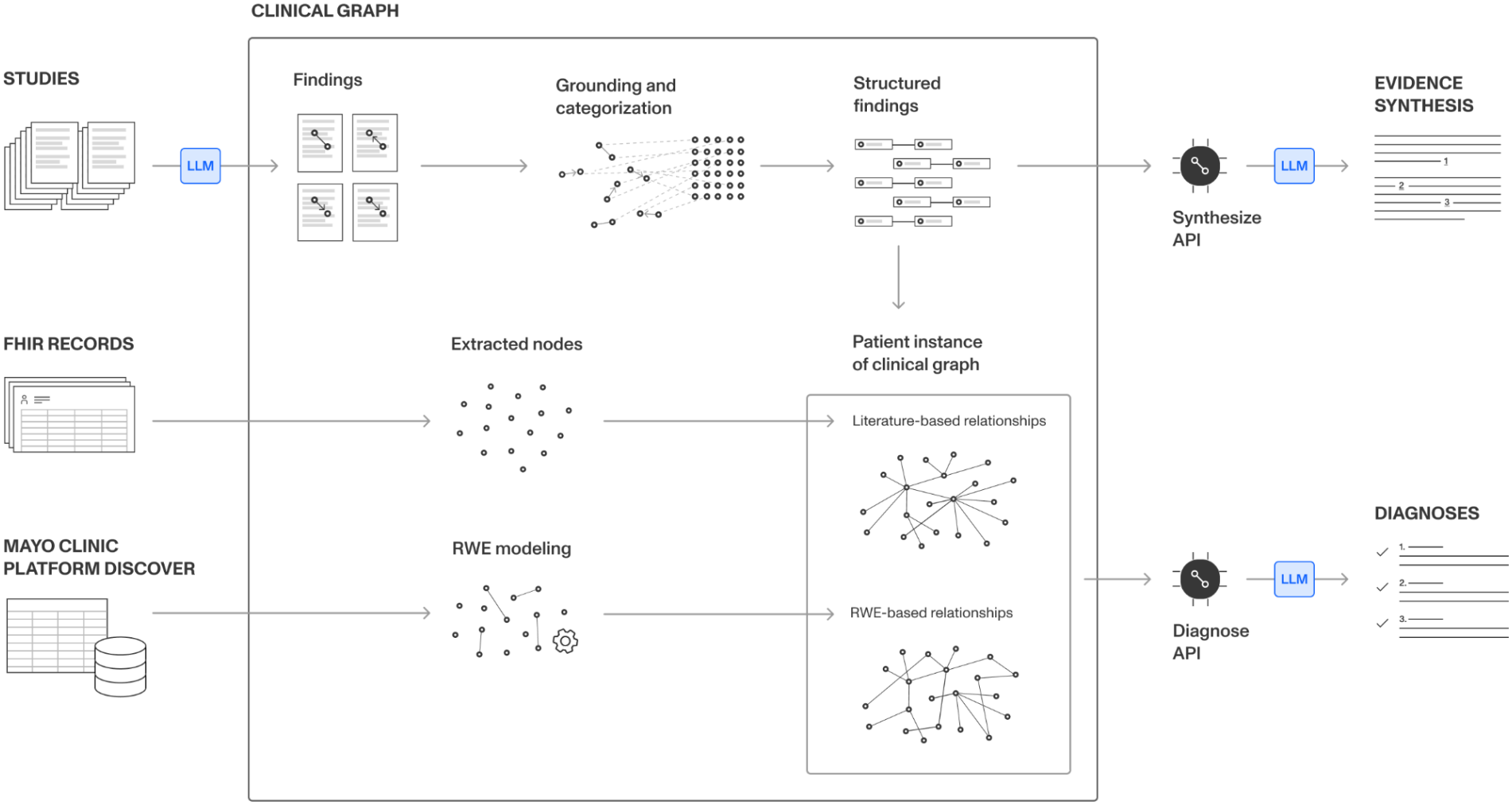
Clinical Graph construction pipeline.

**Figure 2.**
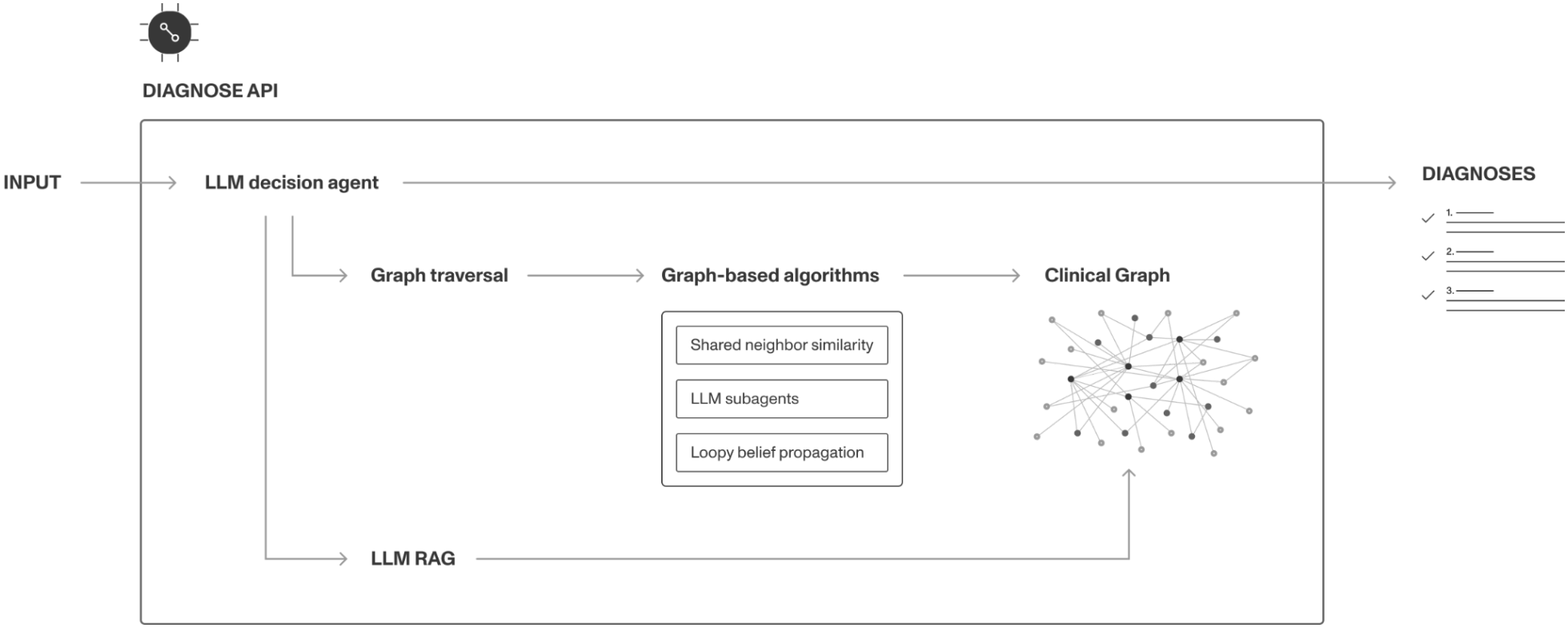
Graph-based diagnosis algorithm.

The atomic unit of of the ClinicalGraph — the association — is structured to capture the heterogeneity and uncertainty both in how concepts are defined within and across domains (e.g., as variation in naming conventions, definitions and measurement approaches), and how relationships between these variable concepts differ under different contexts (e.g., populations, individuals, cells). Associations are always extracted true-to-source, such that no transformations are done on extracted findings to alter either the naming conventions of the variables or the statistical association reported between any two variables. Associations are stored with their statistic type, confidence interval, and p-value to capture the uncertainty in the reported association between any two variables. Further, sources are parsed for information on context (e.g., study population, geography, etc.), such that any reported association can be explicitly tied to the context in which it was measured.

Statistical associations are enriched via a grounding process to match variables to concepts derived from standard vocabularies. The purpose of this grounding is to enable single associations to be aggregated into and analyzed as relationships between higher-level concepts curated in external ontologies and vocabularies. As each association is structured with its statistic type, value, and measure of uncertainty, aggregating these associations into relationships includes generating analysis of statistical effects, across sources and context. For a detailed description of construction of the ClinicalGraph, see Supplement 1.1.

### Differential Diagnosis

We describe a differential-diagnosis service built on the ClinicalGraph. The diagnosis service integrates with EHR software and performs a graph-traversal and scoring procedure that aggregates evidence across edges in the ClinicalGraph to produce a ranked differential diagnosis based on data from an individual’s EHR. A traversal algorithm explores the nodes in the ClinicalGraph related to clinically important values taken from the EHR to discover candidate diagnoses. Candidates are ranked according to a set of graph-based algorithms, including shared neighbor similarity and loopy belief propagation performed over edges derived from RWD, and an LLM subagent that ties data from the EHR alongside the ClinicalGraph as well against terms in guideline statements. A separate subagent retrieves relevant context from lab tests identified in the EHR using a local lab interpretive handbook.

The service uses a central decision agent to orchestrate algorithms and agents, and aggregates the collected evidence for each ranked candidate to produce a final list of diagnoses, sorted by relative likelihood. Each output diagnosis is accompanied by an explicit reasoning trace citing the specific pieces of evidence from the knowledge graph contributing to its score, distinguishing this architecture from the post hoc free-text justifications produced by general-purpose LLMs.

### Evidence Synthesis

The structure of data used as the basis for the ClinicalGraph is shown to be valuable for retrieval-augmented generation-based (RAG) evidence synthesis for clinical question answering. After submission of natural-language queries an agent-based retrieval-and-rerank algorithm retrieves guideline and evidence statements from the ClinicalGraph, which involves semantic, sparse, and LLM-reasoning based search over the ClinicalGraph. The service then generates a response with fully cited guideline statement-level rationale along with a transparent assessment of evidence quality and therefore confidence.

### Analytical Approach

#### DiReCT

The DiReCT benchmark is built from de-identified clinical notes drawn from the MIMIC-IV database (15, 16). We evaluated a subset of DiReCT cases that do not require interpretation of imaging data (n = 132). The DiReCT data set provides FHIR compatible patient records, including conditions, test results, medical history, active or recent medications, social determinants of health, and other relevant domains derived from the real word clinical documentation describing patients admitted to the intensive care unit of a large tertiary care academic medical center (15).

We generated unique patient graphs for each of these FHIR records and submitted them to the graph-based diagnosis service to generate a ranked list of final diagnostic predictions. An LLM judge scored each predicted response against the ground-truth diagnosis; the LLM-judgment pipeline followed an approach described previously (17).

The diagnosis service was compared against a panel of general-purpose large language models: Anthropic Sonnet 5, Opus 4.6, Google Gemini 3.1 (Pro), OpenAI GPT 5.6 luna and 5.6 sol, as well as health specific models medGemma (27b). All comparator models were evaluated through their official API services except for medGemma, which was deployed on Google Vertex AI.

We ran all models on the DiReCT dataset 3 times and computed average accuracy as well as standard deviation, 95% confidence interval and p values with Welch’s test.

The primary outcome was Top-1 diagnostic accuracy: the proportion of cases for which the single highest-ranked predicted diagnosis matched the ground-truth diagnosis, as judged by the LLM-judgment pipeline. To assess whether the diagnosis service relies on shortcut patterns involving familiar distractors, we introduced distractors, in the form of unrelated FHIR resources, into the patient bundles to introduce noise, more realistic to EHR records in the real world. Distractors were identified by randomly sampling from all conditions, medications and labs in the DiReCT data set, using a gpt-5.4 model to judge the applicability of the distractor based on a predefined set of rules described in Supplement 1.2.

#### Med-QA

The evidence synthesis service was then evaluated on 500 clinical vignettes sampled from the publicly available MedQA-USMLE-4-options dataset (1), using the same random seed (62) used in independent evaluations by others (14). In addition to selecting an answer choice, the rationale and citations for every response were also provided by the evidence service; a sample of these outputs are available as supplementary data. An LLM judge (gpt-4.1-2025-04-14) was used to extract the final answer choice from each response and compare it against the reference key, with regex-based extraction run in parallel as a consistency check.

## Results

### Differential Diagnosis

On the DiReCT non-imaging subset (n=132), the graph-based diagnosis service achieved superior Top-1 accuracy compared with all LLMs evaluated when averaged over 3 runs: 68.2% (95% CI, 64.5, 71.9), compared with 65.4% for both gpt-5.6-luna (95% CI, 59.7, 71.1) and claude-sonnet-5 (95% CI, 64.4, 66.4), and 63.9% for gpt-5.6-sol (95% CI, 59.2, 68.6, p=0.04), 63.4% for claude-opus-4.8 (95% CI, 60.4, 66.4, p=0.01), 47.2% for gemini-3.1-pro (95% CI, 43.2, 51.2, p<0.001) and 42.7% for medgemma (95% CI, 36.0, 49.4, p<0.001) as shown in Table 1.

**Table 1.**
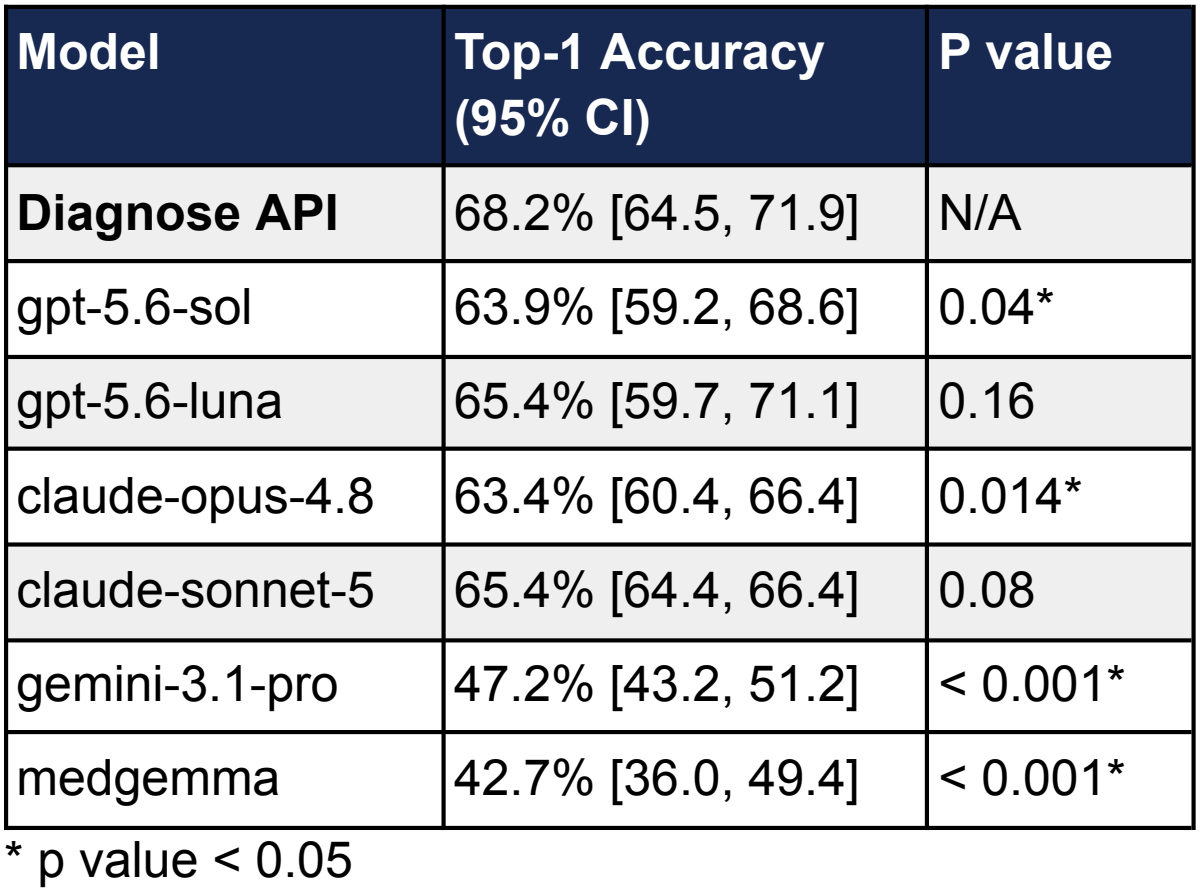
DiReCT, subset of cases without imaging data (n = 132)

To assess whether the diagnosis service relies on shortcut patterns involving familiar distractors, we introduced additional FHIR resources to the patient bundle. Introducing inactive and active FHIR resources related to body systems outside of the ground truth diagnosis resulted in a modest −1.7% (66.5% top1 accuracy) change in accuracy over 3 runs, indicating non-significant change in accuracy under noisy FHIR input data.

Of the 42 DiReCT cases answered incorrectly consistently by the graph-based services, 23 were also consistently missed by every frontier model evaluated, while 19 were consistently answered correctly by at least one comparator.

### Evidence Synthesis

#### USMLE

We evaluated the evidence synthesis service using 325 multiple-choice questions drawn from the publicly accessible official USMLE sample exams (Step 1, Step 2 CK, and Step 3). Questions containing images were removed. Each question was evaluated by submitting the raw query text to the evidence synthesis service, with no additional prompting.

Using sample exam data provided by the USMLE (18), the evidence synthesis service achieved a score of 100% on Step 1, 2 CK, and 3. The evidence synthesis service provided a more up-to-date answer for question 125 on Step 3 and question 14.1 on Step 2 CK by incorporating more recent evidence-based guidelines. When the knowledge graph was restricted to pre-2022 sources, the evidence service selected the answers as provided in the original USMLE evidence key. See supplementary data for the full text of queries and responses, and Supplement 1.3 for explanations for deviations from the original answer key.

#### Med-QA

On the 500-question MedQA sample (seed = 62), the evidence synthesis service achieved an accuracy of 95.1% (95% CI, 90.2, 100.0), similar to or exceeding performance by publicly available frontier models, Gemini 3.1 Pro (96.1%; 95% CI, 95.8, 96.4), GPT-5.2 (93.9%; 95% CI, 92.1, 95.6), Claude Opus 4.6 (95.2%; 95% CI, 93.4, 97.0), as well as OpenEvidence (89.6%), and UpToDate Expert AI (88.4%), as reported by Vishwanath et al. (14), shown in Table 2. Of the 11 MedQA cases consistently answered incorrectly by the evidence synthesis service, 3 were also consistently missed by every frontier model evaluated, while 6 were consistently answered correctly by at least one comparator.

**Table 2.** MedQA accuracy (n = 500 questions; seed = 62)

| **Model** | **Accuracy (95% CI)** |
|---|---|
| Synthesize API | 95.1% [90.2, 100.0*] |
| Gemini 3.1 Pro | 96.1% [95.8, 96.4] |
| GPT-5.2 | 93.9% [92.1, 95.6] |
| Claude Opus 4.6 | 95.2% [93.4, 97.0] |
| OpenEvidence** | 89.6% |
| UpToDate Expert AI** | 88.4% |

\*CI capped at 100%.
\*\*Reported by Vishwanath et al. (14).

### Input Variation

To examine the robustness of a combined FHIR and graph-based architecture, we perturbed the format of the input amongst vignettes taken from the MedQA dataset by randomizing the order of answer choices without altering the question text or correct answer. Accuracy varied by less than 1 percentage point across three randomizations (+0.3% from baseline, SD 0.3). Compared with Gemini 3.1 Pro (−0.9%, SD 0.87), GPT 5.2 (−0.3%, SD 0.75) Claude Opus 4.6 (+0.5%, SD 0.50), our evidence synthesis algorithm had the least deviation from baseline and lowest standard deviation, signaling robustness and consistency on reasoning.

To assess whether the results depend on shortcut patterns involving familiar distractors, we replaced incorrect choices with unrelated options. For each question, 1-4 incorrect choices were replaced with unrelated options sampled from the MedQA answer key, and, in one variant, a distractor was replaced with “unknown.” Accuracy increased as distractors were replaced, +1.4% when replacing one choice and +5.8% when replacing 3 choices. In contrast to previously reported performance (6), LLMs now perform similarly: Gemini 3.1 Pro (+0.5%, +3.7%), GPT 5.2 (+0.9%, +4.7%), Claude Opus 4.6 (+1.4%, +4.2%).

## Discussion

We describe a novel quantitative graph-based architecture whose transparent and traceable architecture is shown to be useful to address failure modes common to LLMs. In this benchmark evaluation, algorithms with access to a quantitative clinical knowledge graph achieved accuracy comparable to or significantly exceeding the most advanced frontier models available on both differential diagnosis and exam-style evidence synthesis while resolving all responses to traceable evidence.

The results should be interpreted against the limits of benchmarks themselves. Accuracy on curated multiple-choice vignettes is approaching saturation. While LLM accuracy has steadily improved, both MedQA and USMLE datasets are publicly available and may already serve as substrate for model training. Notably, the standard in clinical care has always been higher than accuracy alone. In human medical training, consistency, explainability and the ability to express uncertainty have always been important qualities in clinical decision making.

The behavior of a system under perturbation is in this context equally important to accuracy. Accuracy of the graph-based evidence service varied by less than one percentage point across three randomizations of answer-choice order, demonstrating that a graph-based architecture is resilient to changes in input formatting and distractor manipulation. LLMs, in contrast, are brittle in the face of simple variations in input formatting, suggesting that they rely on superficial formatting to construct their response (6).

The distribution of errors is further informative as failure modes determine how a decision-support tool behaves at the margins of its competence. Nearly half of the cases consistently answered incorrectly by the evidence synthesis (6 of 11) and diagnosis services (19 of 42) were consistently answered correctly by at least one comparator, suggesting distinct and potentially complementary failure modes.

Errors attributable to the graph mainly fell into two categories: subtype mismatch, selecting an adjacent but clinically related node, and over-prioritization of background risk (i.e. prioritizing cardiac risk factors in a patient with GI symptoms). These modes differ from the failure modes reported for LLMs and are addressable by extension or correction of the graph and of its node resolution which occurs continuously rather than via sporadic retraining.

The approach described here offers several other advantages. First, the quantitative nature of the substrate allows explicit incorporation of evidence-derived risk ratios and conditional probabilities rather than lexical associations. Second, the graph returns traceable metadata on the studies and populations from which those data are derived. Third, the deterministic nature of graph-based solutions allows for quantitative descriptions of confidence and uncertainty. Consequently, knowledge graph grounding improves the provenance and auditability of LLM outputs and can constrain hallucinations.

The practical case for a traceable architecture is also regulatory, not just epistemic. Decision support systems which cannot reliably disclose the basis of their recommendations require significant additional scrutiny under regulatory regimes (19, 20). The rationales LLMs produce are themselves generated text and are not guaranteed to reflect the computation which produced them (9, 21). This introduces additional risk in clinical care, where the fluency and confidence of LLM responses can lead even trained clinicians to be fooled (22–25). The graph architecture allows for provenance control, versioning, and retrospective audit which are difficult to produce using generative systems alone.

The present approach has a number of limitations. First, the total number of cases evaluated is constrained by the availability of expert-constructed examples. Second, the current architecture does not accommodate imaging data. Third, graph-based architectures are bounded by what has been published in the literature or observed in real-world data. Concepts that are rare or poorly studied may be underrepresented, though uncertainty can be surfaced quantitatively in the knowledge graph, whereas LLMs may generate plausible answers regardless of the quality of the evidence. Similarly, the graph inherits the publication bias, population composition, and design limitations of its source studies. Last, since graph construction involves an LLM-based extraction pipeline, extraction error remains a source of potential inaccuracy.

These findings demonstrate that quantitative knowledge graphs provide an useful architecture for clinical decision support achieving comparable or superior performance to frontier LLMs while preserving consistency and transparency. The value of such systems is not solely in providing the correct answer, but rather that behavior is reproducible, that failures are interpretable and correctable, and that recommendations and certainty can be audited.

## Data Availability

Due to the proprietary nature of the algorithms and data integrations used in this study, the underlying custom code cannot be made publicly available. However, the methodology is fully detailed within the manuscript and can be made available for peer review as well upon request by researchers to reproduce the results of the study.

## References

1. Jin D, Pan E, Oufattole N, Weng WH, Fang H, Szolovits P. What Disease Does This Patient Have? A Large-Scale Open Domain Question Answering Dataset from Medical Exams. Appl Sci. 2021;11(14):6421.

2. Tordjman M, Liu Z, Yuce M, et al. Comparative benchmarking of the DeepSeek large language model on medical tasks and clinical reasoning. Nat Med. 2025. doi:10.1038/s41591-025-03726-3

3. Brodeur PG, Buckley TA, Kanjee Z, et al. Performance of a large language model on the reasoning tasks of a physician. Science. 2026. doi:10.1126/science.adz4433

4. Gilson A, Safranek CW, Huang T, et al. How Does ChatGPT Perform on the United States Medical Licensing Examination (USMLE)? The Implications of Large Language Models for Medical Education and Knowledge Assessment. JMIR Med Educ. 2023. doi:10.2196/45312

5. Gong H, Bang Y, Lee HG, Baik SW. Knowledge-Practice Performance Gap in Clinical Large Language Models: Systematic Review of 39 Benchmarks. J Med Internet Res. 2025. doi:10.2196/84120

6. Gu, Y, Fu J, Lieu X, et al. Evaluating the robustness and readiness of large frontier models on health AI applications. Nature Medicine 2026. 10.1038/s41591-026-04501-8

7. Shah, N.H., Sehgal, N., Ashley, E.A. et al. Lessons from deploying the ChatEHR system at Stanford Medicine. Nat Med (2026). 10.1038/s41591-026-04574-5

8. Wu, David, et al. “First, do NOHARM: a medical safety benchmark and randomized study of physician and AI teaming on clinical consultations.” arXiv preprint 2512.01241(2025).

9. Turpin M, Michael J, Perez E, Bowman SR. Language models don’t always say what they think: unfaithful explanations in chain-of-thought prompting. In: Advances in Neural Information Processing Systems 36 (NeurIPS 2023). 2023.

10. Wu, K., Wu, E., Wei, K. et al. An automated framework for assessing how well LLMs cite relevant medical references. Nat Commun 16, 3615 (2025). 10.1038/s41467-025-58551-6

11. Steinkamp J, Kantrowitz JJ, Airan-Javia S. Prevalence and sources of duplicate information in the electronic medical record. JAMA Netw Open. 2022;5(9):e2233348. doi:10.1001/jamanetworkopen.2022.33348

12. Shanshan Lin, Rolf H.H. Groenwold, Hemalkumar B. Mehta, et al. Addressing Missingness in Predictive Models That Use Electronic Health Record Data. Ann Intern Med.2025;178:1451–1463. [Epub 9 September 2025].doi:10.7326/ANNALS-24-01516

13. Getzen, E, Ruan, Y, Ungar, L, and Long, Q (2022). Mining for Health: A Comparison of Word Embedding Methods for Analysis of EHRs Data. medRxiv. DOI: 10.1101/2022.03.05.22271961.

14. Vishwanath K, Alyakin A, Ghosh M, et al. General-purpose large language models outperform specialized clinical AI tools on medical benchmarks. Nat Med. 2026. doi:10.1038/s41591-026-04431-5

15. Johnson, A.E.W., Bulgarelli, L., Shen, L. et al. MIMIC-IV, a freely accessible electronic health record dataset. Sci Data 10, 1 (2023). 10.1038/s41597-022-01899-x

16. Johnson, A., Pollard, T., Shen, L. et al. MIMIC-III, a freely accessible critical care database. Sci Data 3, 160035 (2016). 10.1038/sdata.2016.35

17. Muti, Valentina Bui, Eugénie Dulout, and Ziquan Fu. “MedCase-Structured: A Text-to-FHIR Dataset for Benchmarking Diagnostic Reasoning in Clinically Realistic EHR Settings.” arXiv preprint 2605.30295 (2026).

18. Kung TH, Cheatham M, Medenilla A, Sillos C, De Leon L, et al. (2023) Performance of ChatGPT on USMLE: Potential for AI-assisted medical education using large language models. PLOS Digital Health 2(2): e0000198. 10.1371/journal.pdig.0000198

19. U.S. Food and Drug Administration. Clinical Decision Support Software: Guidance for Industry and Food and Drug Administration Staff. January 6, 2026

20. Regulation (EU) 2024/1689 (Artificial Intelligence Act), Arts. 11, 13 and 14, as amended by Regulation (EU) 2026/1744 (Digital Omnibus on AI).

21. Chen, Yanda, et al. “Reasoning models don’t always say what they think.” arXiv preprint 2505.05410 (2025).

22. Vinas A, Blanco F, Matute H (2026) Doctors vs. Algorithms: Physicians, too, struggle to learn from evidence that contradicts AI suggestions. PLOS Digital Health 5(7): e0001490. 10.1371/journal.pdig.0001490

23. Jabbour S, Fouhey D, Shepard S, et al. Measuring the Impact of AI in the Diagnosis of Hospitalized Patients: A Randomized Clinical Vignette Survey Study. JAMA. 2023;330(23):2275–2284. doi:10.1001/jama.2023.22295

24. Tschandl, P., Rinner, C., Apalla, Z., Argenziano, G., Codella, N., Halpern, A., Janda, M., Lallas, A., Longo, C., Malvehy, J., Paoli, J., Puig, S., Rosendahl, C., Soyer, H. P., Zalaudek, I., & Kittler, H. (2020). Human–computer collaboration for skin cancer recognition. Nature Medicine, 26(8), 1229–1234. 10.1038/s41591-020-0942-0

25. Shekar S, Pataranutaporn P, Sarabu C, Cecchi GA, Maes P. People overtrust AI-generated medical advice despite low accuracy. NEJM AI. 2025. Article ID AIoa2300015.

